# Resected Breast Cancer Brain Metastases and Paired Primaries: Clinicopathologic and Genomic Assessment According to Neoadjuvant Chemotherapy Response

**DOI:** 10.64898/2026.11.30.26369347

**Authors:** Bohan Ning, Darshan Shimoga Chandrashekar, Gian Piero Carames, Valeria Dal Zotto, Andrea G. Kahn, Michelle Garlin Politis, Courtney F. Connelly, Christina Appin, Xiaoxian Li, Shuko Harada, Shi Wei, Hanina Hibshoosh, Lei Huo, Jia Xu, Hua Guo

## Abstract

Despite significant advances in systemic therapy, breast cancer brain metastases (BCBM) carry a particularly poor prognosis. The clinicopathologic and biologic features of BCBM developed after neoadjuvant chemotherapy (NAC) remain poorly characterized and limited data been reported stratified by NAC exposure and response status. A pathology-based assessment of 74 BCBM with paired primary breast cancer (PBC) were performed, resected at our institution between 2011 and 2024. Our cohort was grouped as NAC-pCR (n = 18), NAC-RD (residual disease, n = 21), and non-NAC (n = 35). Brain metastasis was the initial site of distant dissemination in 46 patients (62.2%), of which 15 were NAC-pCR. Brain-only metastatic disease after pCR (83.3%) were significantly more frequent than NAC-RD (52.4%) and non-NAC (34.3%) patients, *P* = 0.003. Brain metastasis-free interval (BMFI) is shorter in primary TNBC with NAC-RD (*P* = 0.02), compared with those in other treatment groups, whereas BMFI and BMOS did not differ by NAC groups. Receptor subtype conversion occurred in 21 pairs (28.4%) and was more frequent after NAC (41.0% vs 14.3% non-NAC; *P* = 0.018), which happened more in HER2+ but not triple-negative PBC (*P* for interaction = 0.005). Overall, hormone receptor loss was the most common change (42.9%), also frequently after NAC. Among 42 HER-negative BCBM, 21 were HER2-low and 3 HER2-ultralow (57.1% combined). Exploratory whole-exome sequencing showed limited overlap of somatic alteration and different OncoKB-actionable alterations in matched PBC-BCBM pairs. NAC-pCR BCBM demonstrated DNA damage response-related alterations and numerically higher tumor mutational burden than NAC-RD group (median, 18.57 vs. 10.68 mutations/Mb; *P*= 0.11). In conclusion, receptor conversion in resected BCBM is associated with prior NAC exposure, especially in HER2-poisitve tumors, in our cohort. More than half of HER2-negative BCBM fall in the HER2-low or ultra-low categories. These data support biomarkers retesting with HER2-spectrum reporting on resected BCBM, particularly post-NAC. Additionally, NAC-pCR BCBM may be associated with DNA damage response and is suggested to have a distinct clinical presentation.

## Introduction

Breast cancer (BC) is the most commonly diagnosed malignancy among women worldwide and a leading cause of cancer-related mortality^1^. Breast cancer brain metastasis (BCBM) occurs in up to 30% of patients with metastatic BC and carry a particularly poor prognosis, with median overall survival varies by subtype from approximately 18.9 months in hormone receptor-positive (HR+)/HER2-positive (HER2+) disease to 4.4 months in triple-negative breast cancer (TNBC)^2,3^. Beyond survival, BCBM disproportionately affects younger patients and is associated with severe neurological morbidity, profoundly diminishing quality of life^4^.

Neoadjuvant chemotherapy (NAC) is standard for stage II–III HER2+ BC and TNBC, and pathologic complete response (pCR) is strongly associated with improved event-free and overall survival^5^. Dual HER2 blockade^6^ in HER2+ BC and immune checkpoint inhibition in TNBC^7^ have further raised pCR rates, however, improved systemic disease control has not translated into reduced central nervous system (CNS) relapse rates, and the effect of pCR on CNS relapse is unclear. In the EORTC 10994/BIG 1-00 trial, achieving pCR was showing an increase in the proportion of patients with CNS metastases as first distant relapse site^8^. De Moura Leite *et al.* reported in a cohort of 1147 patients, CNS recurrence occurred in 72 (6.2%) patients and the overall risk did not differ significantly between pCR and non-pCR (4.7% vs 7.0%, *P* = 0.15), however pCR predicted a reduced risk in HER2+ disease (4.4% vs 14.7% , *P* = 0.003)^9^. With long-term follow-up, the brain was the most common distant site after pCR across all subtypes^10^. In European GAMBIT study of 1192 patients who achieved pCR with TNBC or estrogen receptor-low/HER2-negative disease, 5-years cumulative incidence of any CNS relapse (CNS-any) was lower than in RD cohort (3.6% vs 7.0%), with overall incidence of CNS reaches 7.5%, including 6.9% presenting as isolated CNS relapse^11^. These data challenge the assumption that pCR confers durable protection against relapse and suggest that the CNS may serve as a sanctuary site^12^. Whether BCBM arising after pCR represents a biologically distinct subset of brain metastatic disease or shares clinicopathologic and molecular characteristics with non-pCR tumors has been poorly characterized.

Receptor status frequently differs between the primary breast cancer (PBC) and BCBM, and subtype conversion has been reported in 21% to 44% of resected series^13–16^. Our group previously reported the overall receptor conversion rates in metastatic breast cancer were 18.3%, 40.3%, and 13.7% for ER, PR, and HER2, respectively; and the conversion occurred significantly as a switch from positive to negative receptor status^16^. HER2 receptor switch to a negative in up to 43% of the patients was reported when NAC was combined with trastuzumab^17^. Treatment exposure and response may therefore shape the receptor phenotype of later metastases and provide new therapy target. At the genomic level, brain metastases can harbor potentially actionable alterations not detected in the matched PBC^18,19^. To our knowledge, no published BCBM series has described their phenotype in detail, and whether receptor conversion, HER2-low expression and genomic divergence differ according to NAC exposure and response has not been reported.

The present study assessed a consecutive serial of resected BCBM with matched PBC stratified by NAC exposure and response. The aims were to (1) characterize the clinicopathologic presentation of BCBM, focusing on post-pCR patients; (2) quantify receptor subtype conversion and HER2-spectrum status in matched PBC–BCBM pairs, overall and stratified by NAC; and (3) explore genomic divergence between paired PBC and BCBM, along with genomic features of post-pCR BCBM.

## Materials and methods

### Study Design and Patient Selection

This retrospective single-institution study was approved by the Institutional Review Board of the author’s institution (IRB-300011620). Consecutive patients who underwent neurosurgical resection of BCBM at our institution between January 2011 and December 2024 were identified. Clinicopathologic data were retrieved from the electronic medical record (EMR), including age, pathologic diagnosis, clinical and pathologic stage, systemic therapy, intracranial radiation therapy prior to surgery, sites of metastasis, and follow-up data. Neoadjuvant therapy includes HER2 target therapy for HER2-positive patients. Of 80 resected BCBM, 6 were excluded due to lack of information or insufficient tissue for performing biomarkers, and the final cohort included 74 matched PBC-BCBM pairs.

### Histopathologic Review and Definition of pCR

Available hematoxylin and eosin (H&E) and immunohistochemistry (IHC) slides from PBC and BCBM were reviewed independently by two board-certified breast pathologists, with discordant opinions resolved by consensus. Histopathologic features were evaluated for both the BCBM tissue and the PBC, including Nottingham grade, tumor histology subtype and special features (apocrine, mucinous, lobular, metaplastic, micropapillary features and myxoid changes), and intratumoral stromal reaction density.

For patient treated with NAC, post-treatment resection slides (when available) and pathology reports were reviewed to confirm the tumor response status and that the tumor bed had been submitted entirely. pCR was defined as the absence of residual invasive carcinoma in the breast and axillary lymph nodes (ypT0/Tis ypN0). The cohort was classified as NAC with pCR (NAC-pCR; n = 18), NAC with residual disease (NAC-RD; n = 21), and no NAC (non-NAC; n = 35).

### Receptor Assessment and Definition of Receptor Conversion

For BCBM, archival stained slides were reviewed. Where testing was incomplete, immunohistochemistry (IHC) was carried out on formalin-fixed, paraffin-embedded (FFPE) sections on a VENTANA BenchMark XT platform with FDA-approved antibody (ER clone SP1, PR clone 1E2, HER2 clone 4B5), following the manufacturer’s instructions. HER2 chromogenic in situ hybridization (CISH) was performed for HER2 IHC 2+ cases, using the FDA-approved INFORM HER2 Dual ISH DNA Probe Cocktail assay (Roche Diagnostics, Indianapolis, IN) on either a VENTANA BenchMark XT or VENTANA BenchMark ULTRA automated slide stainer, as previously described^20^. Additional testing was performed for ER and PR in 19 BCBM each and for HER2 IHC in 36 cases, with HER2 CISH in 16 cases. For PBC, receptor status was determined by in-house slides reviewed in 19 cases and from the original pathology report in 55 cases. The primary receptor status refers to the pretreatment core biopsy.

ER and PR were recorded as percentage and intensity of positive nuclear staining. Under ASCO/CAP guidelines, >1% is reported as positive and 1-10% as ER-low positive^21^. For subtype assignment in current study, tumors with 1% to 10% staining were grouped with hormone receptor-negative tumors, in consideration of tumor biology and reflecting our institutional clinical management. ER and PR with >10% were assigned as HR+ group.

HER2 was scored according to the 2023 ASCO/CAP guidelines^22–24^. Among HER2-negative tumors, HER2-low was defined as IHC 1+ or IHC 2+ without amplification, HER2-ultralow as faint or barely perceptible incomplete membrane staining in ≤10% of tumor cells, and HER2-null as no membranous staining. HER2-spectrum assessment was performed with the 74 BCBM cases and the available PBC slides or from primary biopsy pathology report (10 cases only). Tumors were categorized as HR+/HER2−, HR+/HER2+, HR−/HER2+, or TNBC, respectively, for each PBC and BCBM. Receptor conversion was defined as a change in the four-category subtype between the PBC and the BCBM and was counted once per patient. Receptor-level events were tailed separately, as HR gain, HR loss, HER2 gain, or HER2 loss. HER2-spectrum shifts within HER2-negative disease (null, ultralow, low) were analyzed separately and only in available pairs.

### Whole-exome Sequencing (WES) and Variant Calling Analysis

Available FFPE tissue scrolls from 19 BCBMs and 8 PBC were submitted to VANTAGE (Vanderbilt Technologies for Advanced Genomics, Nashville, TN, USA) for DNA extraction, library preparation, and sequencing. DNA yields (PicoGreen) ranged from 4.14 to 118 ng, which is enough for low-input library preparation^25^. Whole exome sequencing was performed on a NovaSeq X platform (Illumina) at a mean depth of 150×. Reads were checked with FastQC, trimmed with Trim Galore^26^, aligned to GRCh38 with BWA-MEM, and duplicate-marked with Picard^27^. Base quality score recalibration was performed according to GATK best practice recommendations to generate analysis-ready reads. Somatic SNVs and indels were called using GATK Mutect2 against a Panel of Normals derived from the 1000 Genomes Project^28^ with filtering adjusted for FFPE artifacts. Variants were annotated with ANNOVAR and OncoKB (accessed March 2026)^29^. Alterations with OncoKB sensitivity levels 1–4 were considered actionable, and resistance-only alterations (R1/R2) were excluded. Variants with a VAF of at least 10% were kept for analysis^30^. Mutational landscapes were analyzed with maftools^31^, and Tumor mutational burden (TMB) was calculated using the Python-based pyTMB tool (https://github.com/bioinfo-pf-curie/TMB) according to previously published parameters^32^. Subgroup mutation enrichment was tested with Fisher’s exact test (maftools clinicalEnrichment). Given the exploratory design, P < 0.10 was considered significant.

### Comparative analysis using the pTransNEO dataset for NAC-pCR BCBM cases

Somatic mutation data were obtained from the supplementary tables accompanying Sammut et al.^33^. Variants from HER2+ pCR cases and triple-negative breast cancer (TNBC) pCR cases were extracted. Only exonic and splice-site variants were retained for downstream analysis. The most frequently altered genes were then identified, and their mutation frequencies were compared with those observed in our TNBC BCBM-pCR and our HER2+ BCBM-pCR cohorts.

### Survival Endpoints and Statistical Analysis

The primary endpoints were brain metastasis-free interval (BMFI), brain metastasis overall survival (BMOS) and overall survival (OS) after PBC diagnosis. The cutoff date for follow-up was March 2026. BMFI was the time from primary diagnosis to BCBM diagnosis. Patients with synchronous brain metastasis (n = 2), were excluded from BMFI analysis. BMOS was defined as the time from BM diagnosis to death from any cause, with censoring at last follow-up. Since every patient developed brain metastasis and had neurosurgical resection in our cohort, time-to-event results describe intervals within this cohort and do not estimate risk.

Comparisons of clinicopathologic characteristics between groups were performed using the chi-square test or Fisher’s exact test for categorical variables, as appropriate, and the Student’s t-test or Mann-Whitney U test for continuous variables, depending on the data distribution. Survival was estimated by the Kaplan–Meier method and compared using the log-rank test. The association between NAC and subtype conversion was assessed using logistic regression with an NAC × primary subtype interaction term in TNBC and HER2-positive PBC. Patients with HR+/HER2− PBC (n = 10) were excluded from interaction model because only three received NAC and no conversion events occurred in the non-NAC group, precluding stable estimation. All statistical analyses were conducted in R (version 4.3.2; R Foundation for Statistical Computing, Vienna, Austria), using the “survival” and “survminer” packages for survival analysis and visualization. A two-sided p-value < 0.05 was considered statistically significant.

## Results

### Brain-only Metastatic Disease is More Frequent in Patients Achieving pCR in This Study Cohort

A total of 74 patients with confirmed breast cancer brain metastasis diagnosed between 2011 and 2024 were summarized in Table 1. The median age was 48 years (IQR, 40.0-57.0) at PBC diagnosis and 52.5 years (IQR, 44.0-60.8) at BCBM diagnosis. The median interval from PBC diagnosis to brain metastasis was 29 months (IQR, 16.3-68.0), with two (2.7%) patients had synchronous brain metastasis. At primary presentation, 25 patients (33.8%) had clinical stage II disease, 30 (40.5%) stage III, and 12 (16.2%) stage IV.

**Table 1.**
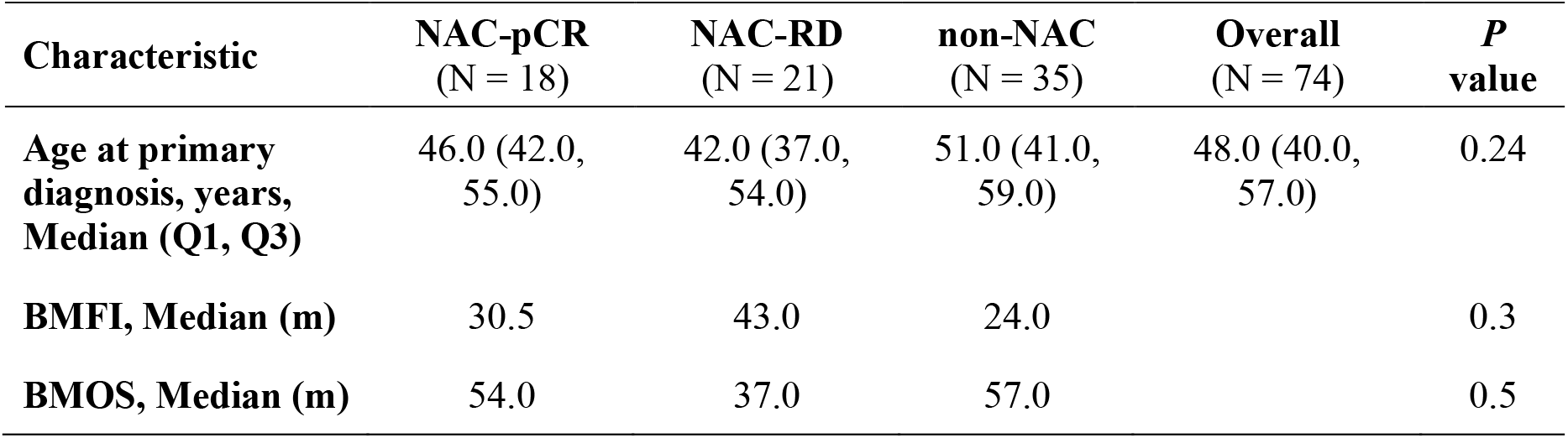
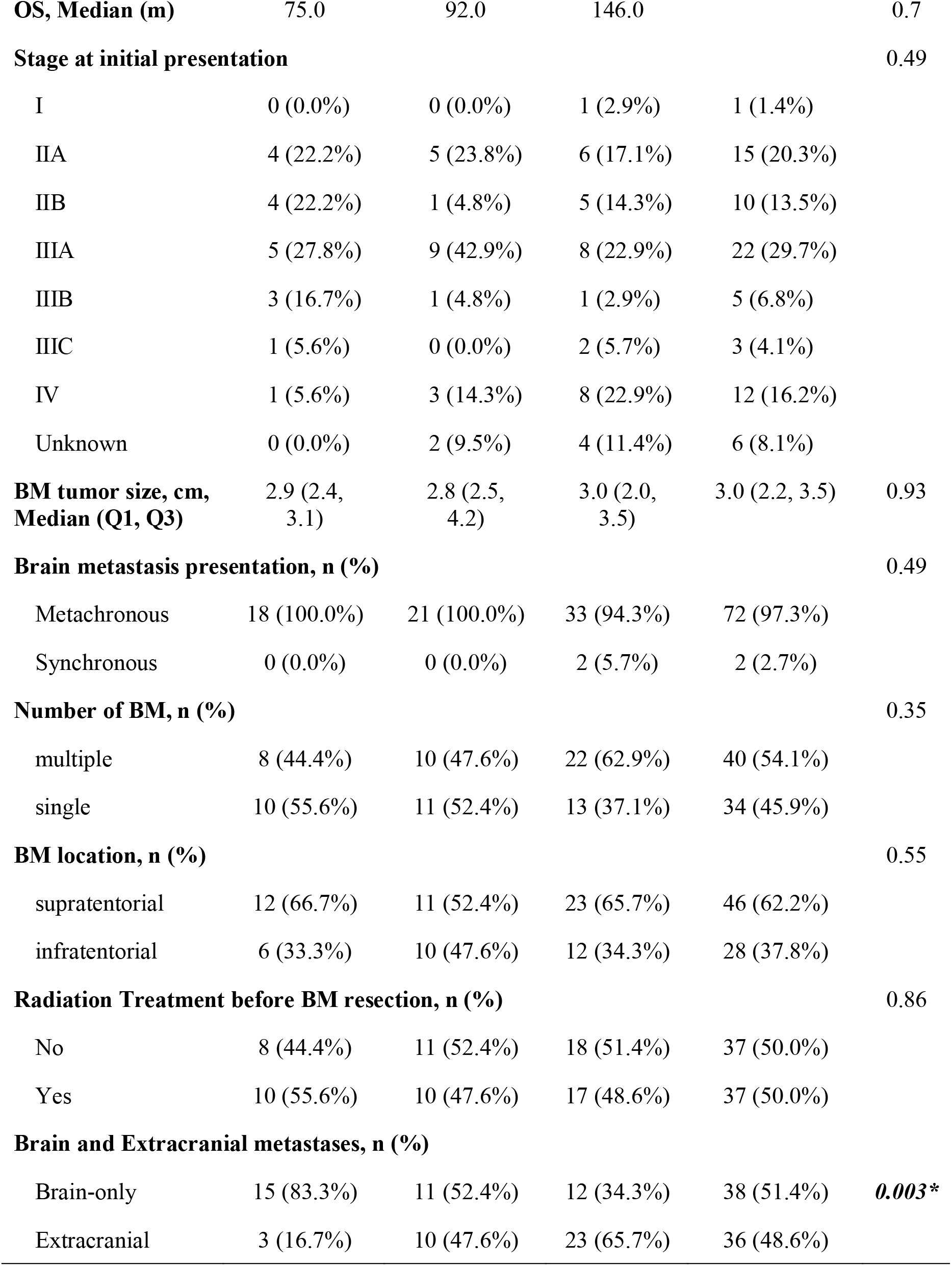
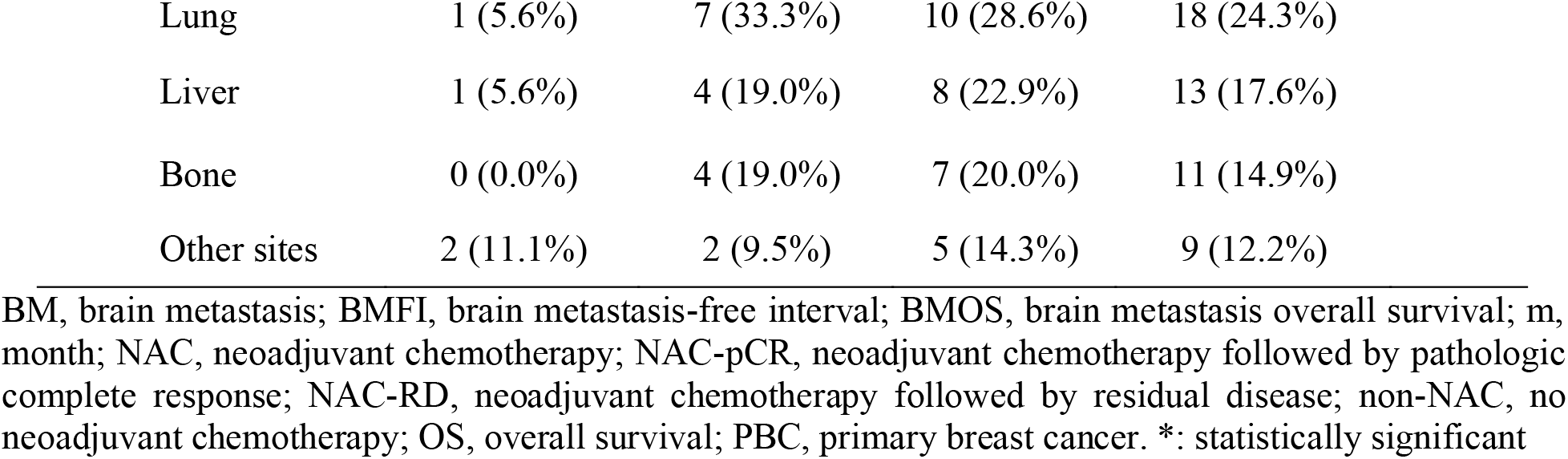
Clinicopathologic characteristics by treatment group.

Brain metastasis was the initial site of distant dissemination in 46 patients (62.2%), of which 15 are after pCR. Brain-only metastatic disease at BCBM diagnosis was present in 15 of 18 patients (83.3%) after pCR, which was significantly more frequent than in the NAC-RD (11/21, 52.4%) and non-NAC (12/35, 34.3%) groups (*P* = 0.003). Eight of 15 cases are TNBC, and 7 of 15 cases are HER2+ PBC. Additional extracranial metastatic disease happened more in NAC-RD and Non-NAC groups of patients, including lung, liver and bone. Tumor size, number and location of brain metastases and prior brain radiotherapy did not differ among the groups (Table 1).

Among the 74 patients, PBC receptor groups were HR+/HER2− in 10 (13.5%), HR+/HER2+ in 21 (28.4%), HR-/HER2+ in 14 (18.9%), and TNBC in 29 (39.2%) (Table 2). Based on NAC exposure and treatment response, 18 (24.3%) achieved pCR after NAC, 21 (28.4%) had residual disease after NAC, and 35 (47.3%) did not receive NAC.

**Table 2.** Receptor conversion between paired PBC and BCBM by treatment group.

| **Characteristic** | **NAC-pCR**<br>(N = 18) | **NAC-RD**<br>(N = 21) | **non-NAC**<br>(N = 35) | **Overall**<br>N = 74 | **p-value**<sup>1</sup> |
|---|---|---|---|---|---|
| **PBC receptor group, n (%)** |  |  |  |  | 0.091 |
| HR+/HER2- | 0 (0.0%) | 3 (14.3%) | 7 (20.0%) | 10 (13.5%) |  |
| HR+/HER2+ | 7 (38.9%) | 7 (33.3%) | 7 (20.0%) | 21 (28.4%) |  |
| HR−/HER2+ | 3 (16.7%) | 1 (4.8%) | 10 (28.6%) | 14 (18.9%) |  |
| TNBC | 8 (44.4%) | 10 (47.6%) | 11 (31.4%) | 29 (39.2%) |  |
| **BCBM receptor group, n (%)** |  |  |  |  | 0.25 |
| HR+/HER2- | 1 (5.6%) | 5 (23.8%) | 10 (28.6%) | 16 (21.6%) |  |
| HR+/HER2+ | 4 (22.2%) | 2 (9.5%) | 7 (20.0%) | 13 (17.6%) |  |
| HR−/HER2+ | 5 (27.8%) | 4 (19.0%) | 10 (28.6%) | 19 (25.7%) |  |
| TNBC | 8 (44.4%) | 10 (47.6%) | 8 (22.9%) | 26 (35.1%) |  |
| **Receptor subtype conversion, n (%)** |  |  |  |  |  |
| Overall | 5/18 (27.8%) | 11/21 (52.4%) | 5/35 (14.3%) | 21/74 (28.4%) | ***0.009\**** |
| HR+/HER2− primary | – | 2/3 (66.7%) | 0/7 (0%) | 2/10 (20.0%) |  |
| HR+/HER2+ primary | 4/7 (57.1%) | 6/7 (85.8%) | 1/7 (14.3%) | 11/21 (52.4%) |  |
| HR−/HER2+ primary | 1/3 (33.3%) | 1/1 (100%) | 1/10 (10.0%) | 3/14 (21.4%) |  |
| TNBC primary | 0/8 (0%) | 2/10 (20.0%) | 3/11 (27.3%) | 5/29 (17.2%) |  |
| **Receptor-level events, n (%)** |  |  |  |  |  |
| HR loss (HR-positive primary) | 3/7 (42.9%) | 5/10 (50.0%) | 1/14 (7.1%) | 9/31 (29.0%) | ***0.047\**** |
| HR gain (HR-negative primary) | 1/11 (9.1%) | 2/11 (18.2%) | 4/21 (19.0%) | 7/43 (16.3%) | 0.88 |
| HER2 loss (HER2+ primary) | 1/10 (10.0%) | 3/8 (37.5%) | 0/17 (0%) | 4/35 (11.4%) | ***0.016\**** |
| HER2 gain (HER2-negative primary) | 0/8 (0%) | 1/13 (7.7%) | 0/18 (0%) | 1/39 (2.6%) | 0.54 |
| **HER2-negative spectrum in BCBM, n (%)** |  |  |  |  | 0.23 |
| HER2-null | 4/9 (44.4%) | 8/15 (53.3%) | 6/18 (33.3%) | 18/42 (42.9%) |  |
| HER2-ultralow | 1/9 (11.1%) | 2/15 (13.3%) | 0 (0%) | 3/42 (7.1%) |  |
| HER2-low | 4/9 (44.4%) | 5/15 (33.3%) | 12/18 (66.7%) | 21/42 (50.0%) |  |
| Conversion in BCBM HER2-negative group, available 7 pairs only | 0/1 (0%) | 2/3 (66.7%) | 2/3 (66.7%) | 4/7 (57.1%) | - |

BCBM, breast cancer brain metastasis; BMFI, brain metastasis-free interval; BMOS, brain metastasis overall survival; NAC, neoadjuvant chemotherapy; NAC-pCR, neoadjuvant chemotherapy followed by pathologic complete response; NAC-RD, neoadjuvant chemotherapy followed by residual disease; non-NAC, no neoadjuvant chemotherapy; OS, overall survival; PBC, primary breast cancer. \*: statistically significant

Although the distribution of PBC receptor subtypes did not differ significantly across the three treatment groups (*P* = 0.092), all 18 patients in the NAC-pCR group had either TNBC (n = 8, 44.4%) or HER2-positive PBC (n = 10, 55.6%; 7 HR+/HER2+ and 3 HR−/HER2+). At initial presentation before NAC, 8 patients (44.4%) had clinical stage II disease, 9 (50.0%) stage III, and 1 (5.6%) stage IV; with 14 (77.8%) clinically node positive. Seventeen of the 18 patients (94.4%) developed BCBM within 5 years of their initial breast cancer diagnosis. Pre-NAC clinical stage was not significantly associated with either brain BMFI or OS in this subgroup. Figure 1 illustrates the detailed clinical timeline and clinicopathologic variables of patients in NAC-pCR group.

**Figure 1.**
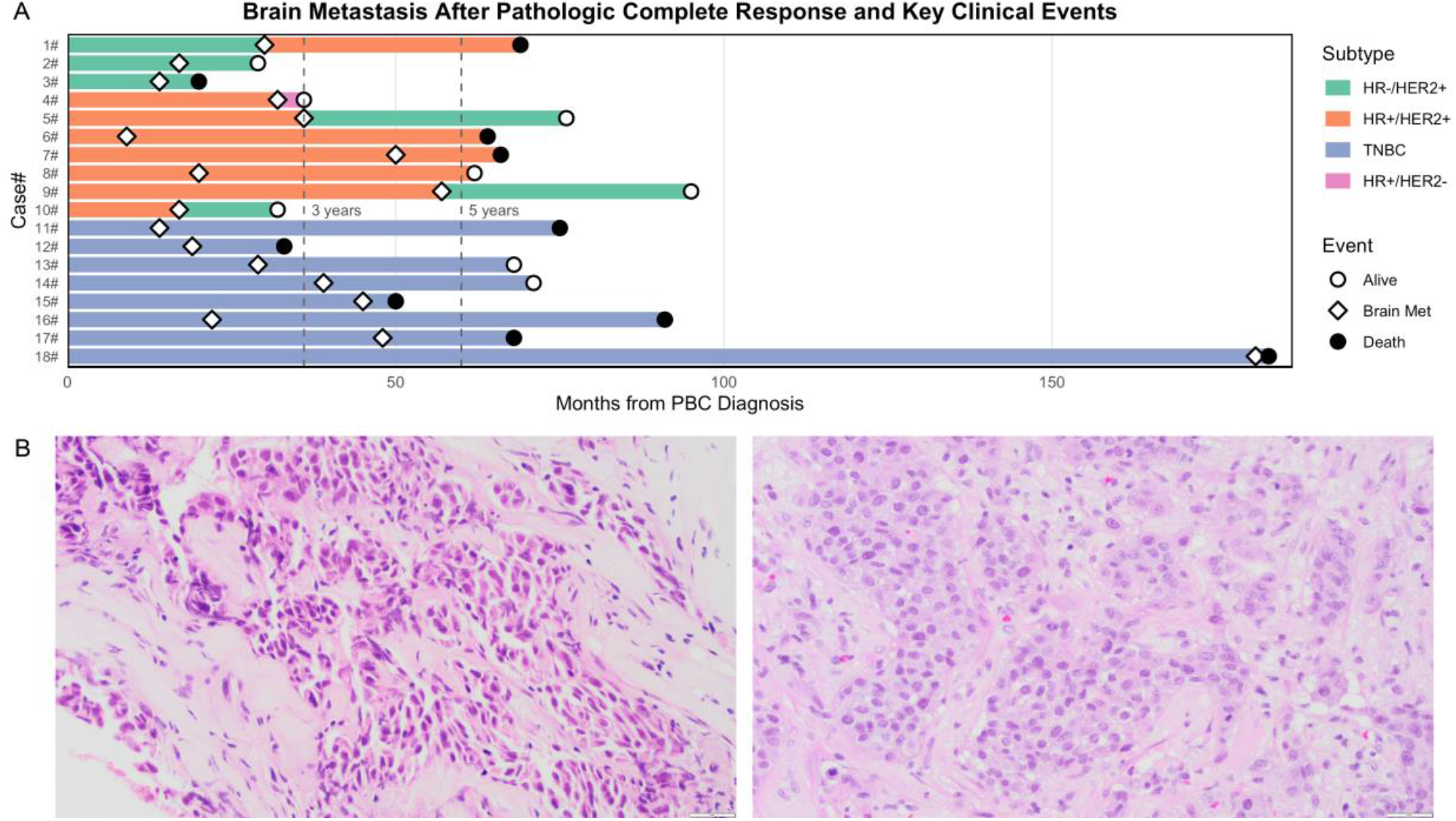
Clinicopathologic characteristics of BCBM following pCR and key clinical events (N = 18). (B) Representative hematoxylin and eosin (H&E)-stained images of a paired NAC-pCR case, which had a receptor conversion from HR−/HER2+ to HR+/HER2+. Left: PBC; right: BCBM. BCBM, breast cancer brain metastases; PBC, primary breast cancer; pCR, pathologic complete response.

Additionally, no significant differences were observed among the three groups for PBC clinical stage, histopathologic review of the brain tumors, including Nottingham grade, tumor histology features and intratumoral stromal reaction density *(data not shown)*.

### Receptor Conversion Occurs More Often after NAC and with HER2+ PBC

Based on receptor assessment of the 74 BCBM tumors, 16 patients (21.6%) were classified as HR+/HER2−, 13 (17.6%) as HR+/HER2+, 19 (25.7%) as HR−/HER2+, and 26 (35.1%) as TNBC (Table 2). Receptor subtype conversion was observed in 21 of 74 (28.4%) matched PBC– BCBM pairs.

Receptor conversion rates differed by PBC subtype, with highest (52.4%) occurred in HR+/HER2+ PBC: 2 of 10 for HR+/HER2−, 11 of 21 for HR+/HER2+, 3 of 14 for HR−/HER2+, and 5 of 29 for TNBC (*P* = 0.048, Table 2; Figure 2A). Among 21 receptor conversion events, HR loss was the most frequent (9/21, 42.9%), followed by HR gain (7/21, 33.3%), HER2 loss (4/21, 19.0%), and HER2 gain (1/21, 4.8%) (Figure 2A). Notably, HR loss occurred in 9 of 31 HR-positive PBC, mainly after NAC (8/9), and HR gain occurred in 7 of 43 HR-negative PBC, of which 71.4% are TNBCs (5/7). HER2 loss (4 of 35 HER2-positive PBC) occurred more often than HER2 gain (1 of 39 HER2-negative PBC).

**Figure 2.**
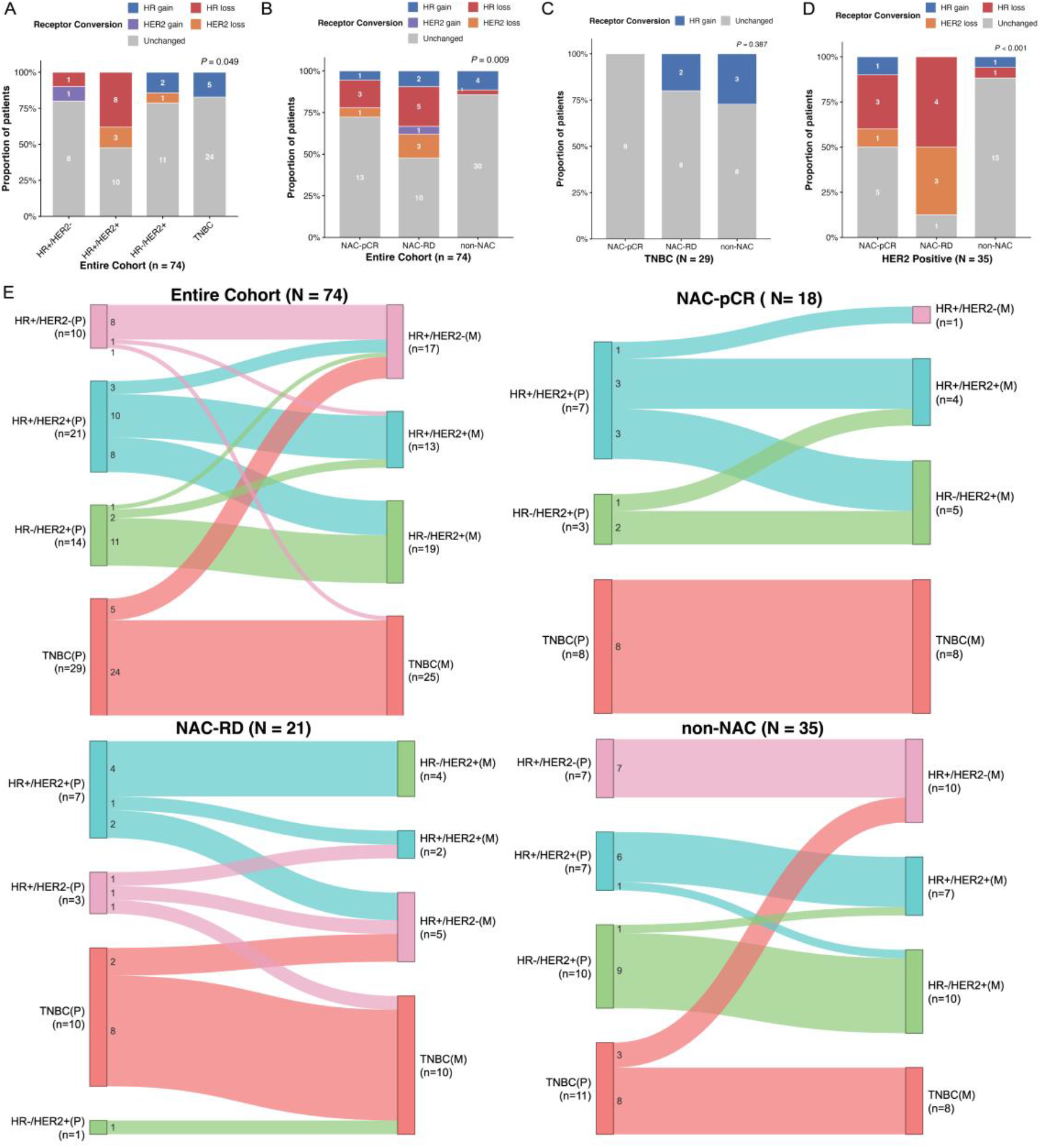
Receptor conversion between PBC and BCBM. **(A)** Proportion of patients with discordant receptor subtypes between the PBC and the BM, by PBC receptor. **(B)** Proportion of patients with discordant receptor subtypes, by treatment group (*P* = 0.009). **(C, D)** Type of receptor change by treatment group within TNBC (n = 29; P = 0.387) **(C)** and HER2-positive (n = 35; *P* < 0.001) **(D)** PBC. Numbers within bars indicate patient counts. **(E)** Sankey diagrams of receptor changes in the full cohort and in each treatment group. P values were calculated using Fisher’s exact test. BCBM, breast cancer brain metastases; NAC, neoadjuvant chemotherapy; NAC-pCR, neoadjuvant chemotherapy followed by pathologic complete response; NAC-RD, neoadjuvant chemotherapy followed by residual disease; non-NAC, no neoadjuvant chemotherapy; PBC, primary breast cancer; pCR, pathologic complete response.

Primary receptor conversion also differed significantly according to NAC exposure and treatment response: 5 of 18 (27.8%) after pCR, 11 of 21 (52.4%) after residual disease, and 5 of 35 (14.3%) without NAC (*P* = 0.009, Table 2, Figure 2B). All 5 conversions in NAC-pCR group were HER2-positive primaries (5 of 10), and none in triple-negative primaries (0 of 8). Overall, receptor conversion was more frequent in patients who received NAC than in those who did not (41.0% vs. 14.3%; *P* = 0.018; odds ratio = 4.09, 95% CI:1.20-16.47), with NAC-RD being the highest in all primary HER2+ and HR+/HER2-negative groups (Table 2). TNBC group didn’t show the trend.

To determine whether the association between NAC exposure and receptor conversion differed by PBC subtype, we performed an interaction analysis in TNBC and HER2-positive tumors. Among HER2-positive PBC, receptor conversion occurred in 12 of 18 with NAC and 2 of 17 without NAC (OR 11.92, 95% CI: 2.62–75.84; *P* < 0.001). Among TNBC PBCs, receptor conversion occurred in 2 of 18 with NAC and 3 of 11 without NAC (OR 0.37, 95% CI: 0.05–2.27; *P* = 0.28). A significant interaction was identified (*P* for interaction = 0.005), with no significant association between NAC exposure and conversion in TNBC, but a markedly stronger positive association in HER2-positive tumors (Figure 2C and 2D). Patients with HR+/HER2− tumors were excluded from this analysis because only three received NAC and no conversion events occurred among non-NAC patients (0/7).

Details of receptor conversion in the full cohort and stratified by treatment response status were shown in Figure 2E. In the NAC-pCR group, the five conversion events are HR loss (3, from HR+/HER2+ to HR−/HER2+), HR gain (1, from HR−/HER2+ to HR+/HER2+) and HER2 loss (1, from HR+/HER2+ to HR+/HER2-). Receptor conversions were not associated with BMFI, BMOS or OS.

### HER2-null, HER2-ultralow and HER2-low expression in HER2-negative BCBM

Of the 74 BCBM tumors, 42 were HER2-negative, including 16 HR+/HER2− and 26 triple-negative, (Table 2). Of consensus assessment of HER2 IHC slides, 18 (42.9%) were HER2-null, 3 (7.1%) HER2-ultralow and 21 (50.0%) HER2-low; 24 of 42 (57.1%) were therefor HER2-low or HER2-ultralow. Twenty-one HER2-low cases included 11 of 16 (68.8%) HR+/HER2- and 10 of 26 (38.5%) triple-negative BCBM, while all three HER2-ultralow were triple-negative. When stratified by NAC response status, HER2-low or HER2-ultralow expression was identified in 5 of 9 (55.6%) NAC-pCR, 7 of 15 (46.7%) NAC-RD, and 12 of 18 (66.7%) non-NAC cases, with no significant difference among groups (*P* = 0.23).

Within the 42 negative HER2 BCBM cases, there are only 7 pairs with available HER2 information in details, in which both the PBC and the BCBM were HER2-negative. All PBC were HER2-low; the BCBM remained HER2-low in 3, was HER2-ultralow in 1, and was HER2-null in 3. No HER2-null or HER2-ultralow PBC was available for paired review, so a shift toward higher expression could not be assessed. In total, HER2 category changed in 4/7 (57.1%) pairs, with limited representation, 2 presented in NAC-RD group and 2 in non-NAC group.

### Brain metastasis-free interval (BMFI) is shorter in primary TNBC with NAC-residual disease

According to PBC receptor subtypes, overall survival of the resected BCBM cohort did not show significant difference (*P* = 0.18; Figure 3A), whereas BMFI is longer for HR+/HER2- patients than HER2-positive and TNBC patients (*P* = 0.0015; Figure 3B). The median BMFI in patients with HR+/HER2− disease (n = 8) was 105 months (95% CI, 82–Not Estimable), whereas the median BMFI was 27 months (95% CI, 18–57) for HER2-positive PBC (n = 35) and 29 months (95% CI, 22–45) for triple-negative PBC (n = 29), significantly shorter when compared with HR+/HER2− tumor. However, there is no significant difference was observed between the HER2-positive and TNBC PBC groups. Two patients with synchronous brain metastases, both with HR+/HER2− PBCs, were excluded from this analysis.

**Figure 3.**
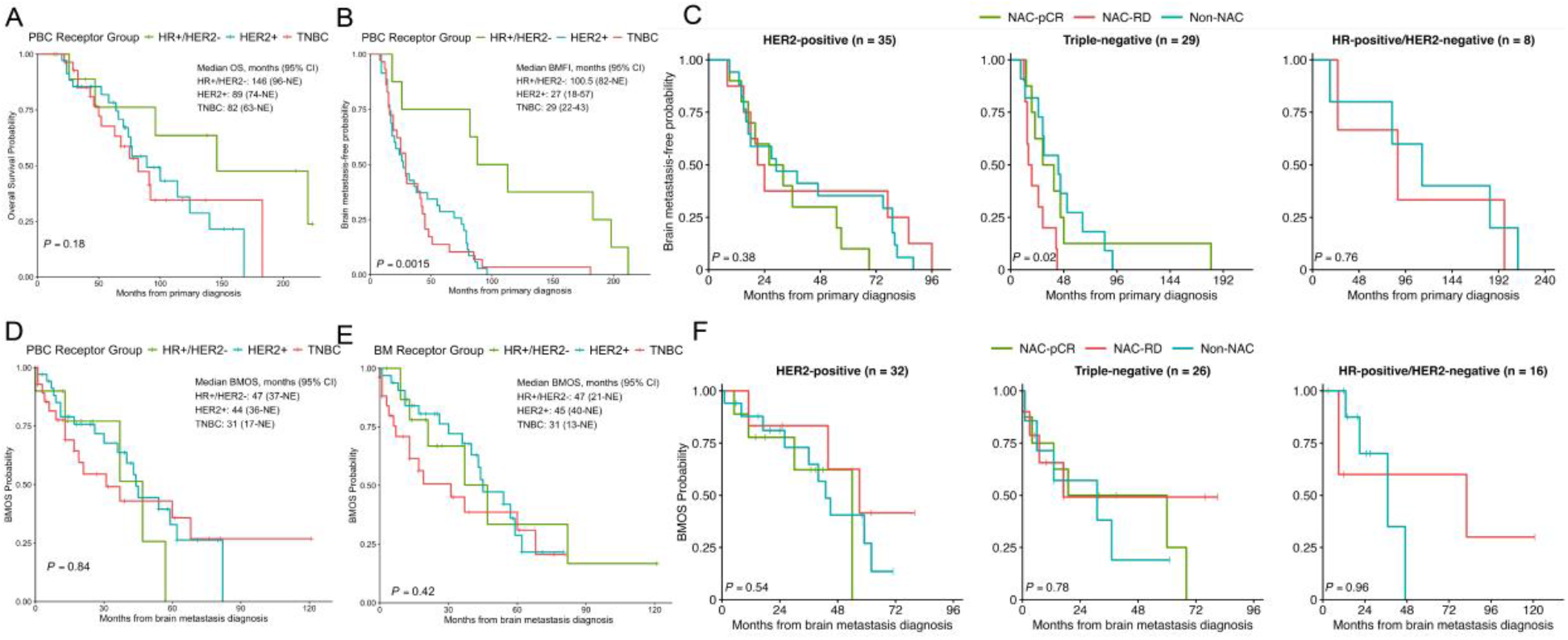
Survival outcomes by receptor subtype and response to NAC. **(A, B)** Kaplan–Meier estimates of OS **(A)** and BMFI **(B)** by PBC receptor subtype. **(C)** BMFI by treatment group (NAC-pCR, NAC-RD and non-NAC), stratified by PBC receptor subtype. **(D, E)** Kaplan–Meier estimates of BMOS by PBC receptor subtype **(D)** and by BM receptor subtype **(E)**. **(F)** BMOS by treatment group (NAC-pCR, NAC-RD and non-NAC), stratified by BM receptor subtype. P values were calculated with the log-rank test. BM, brain metastasis; BMFI, brain metastasis-free interval; BMOS, brain metastasis overall survival; NAC, neoadjuvant chemotherapy; NAC-pCR, neoadjuvant chemotherapy followed by pathologic complete response; NAC-RD, neoadjuvant chemotherapy followed by residual disease; non-NAC, no neoadjuvant chemotherapy; NE, not estimable; OS, overall survival; PBC, primary breast cancer.

Stratified by NAC response, median BMFI was 30.5 months (95% CI, 20–55) for BMBC patients after pCR, 24.0 months (95% CI, 16–77) for NAC-RD, and 43.0 months (95% CI, 27–79) for without NAC tumors, with no significant difference among the groups (*P* = 0.34). In the primary receptor subtype-stratified analysis (Figure 3C), patients with TNBC who had residual disease following NAC showed a significant shorter BMFI compared with those in other treatment groups (*P* = 0.02). In contrast, BMFI did not differ significantly within HER2-positive or HR+/HER2− PBC.

At a median follow-up of 54 months (95% CI, 32-76), 39 of 74 patients (52.7%) had died. BMOS did not differ significantly according to both PBC and BCBM tumor receptor groups (Figure 3D and 3E; *P* > 0.05). Median BMOS was 54 months (95% CI, 19–Not Estimable) in the NAC-pCR group, 57 months (95% CI, 17–NA) in the NAC-RD group, and 37 months (95% CI, 31–NA) in the non-NAC group. Furthermore, no significant differences in BMOS were observed among the NAC-pCR, NAC-RD, and non-NAC groups in receptor subtype-stratified analyses (Figure 3F).

### Exploratory Whole-exome Sequencing (WES) of BCBM and Matched PBC by NAC Response

Nineteen BCBM and 8 PBC samples were sent for exploratory WES, comprising 8 NAC-pCR and 11 non-pCR cases (5 NAC-RD and 6 non-NAC), with 7 pairs. Across the cohort, the most frequently mutated genes of BCBM were *KMT2D* (47%) and *TP53* (42%), followed by *KMT2C, NF1*, and *ZFHX3* (26% each), and *APC, COL2A1, FUBP1, NPC1, NSD1*, and *PIK3CA* (21% each), highlighting the genomic heterogeneity of BCBM (Figure 4A). Receptor subgroup analyses were further explored. In TNBC BCBM, *KMT2D* was the most frequently mutated gene (3/5, 60%), whereas *ALMS1, APC, ASXL2, COL1A1, CREBBP, NF1, NR3C2* and *TP53* were each mutated in 2 of 5 cases (40%) (Supplementary Figure 1A). In HER2-positive BCBM, *TP53* was the most frequently mutated gene (6/10, 60%), followed by *KMT2D* and *KMT2C*; recurrent alterations were also observed in *NPC1, NSD1, PIK3CA* and *ZFHX3* (3/10 each) (Supplementary Figure 1B). In PBC samples (Figure 4B), *KMT2D* and *CUX1* were the most frequently mutated genes (62%), followed by *BRCA1, COL3A1, FANCA, KMT2C, MGA, NCOR1, PMS2* and *TTN* (each 50%). Among these highly mutated genes, mutations of *KMT2D, KMT2C*, and *TP53* were most frequently observed in both PBC and BCBM.

**Figure 4.**
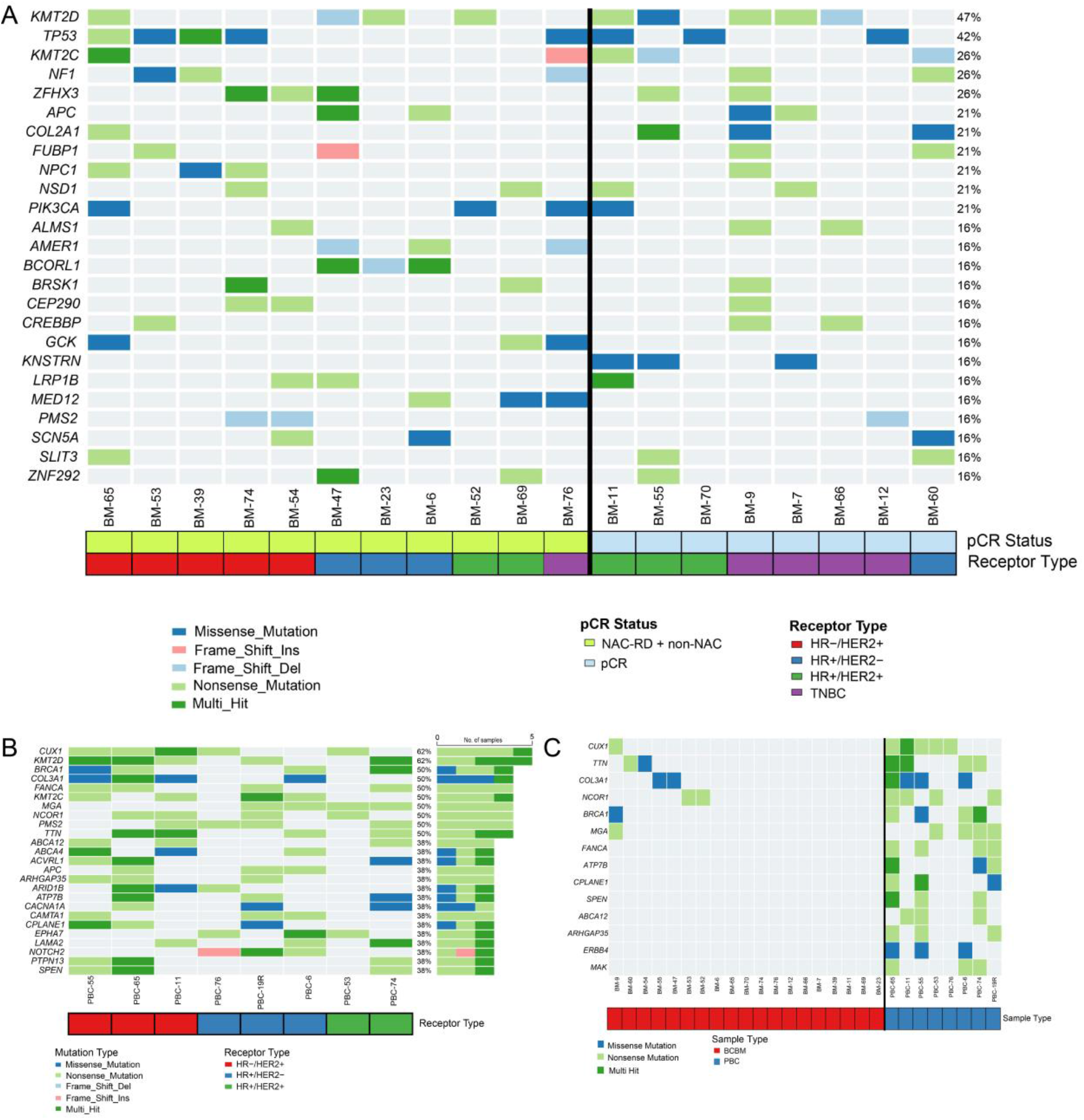
Somatic mutational landscapes of BCBM and PBC. (**A, B**) Oncoprints of the most frequently mutated genes in all BCBM (n = 19) (**A**) and PBC (n = 8) (**B**) specimens. (**C**) Oncoprint of genes mutated more frequently in PBC than in BCBM. BCBM, breast cancer brain metastases; PBC, primary breast cancer.

Among 7 matched PBC-BCBM pairs, 5 pairs (71.4%) shared at least one somatic mutation, but each shared only 1–3 variants (Supplementary Figure 2A). The remaining two pairs shared no mutations (Supplementary Figure 2B). Across the 787 somatic mutations identified in the paired cohort, 20 genes carried an OncoKB therapeutic level of evidence: *PIK3CA* and *PTEN* (Level 1); *BRCA1* and *BRCA2* (Level 3A); 14 genes at Level 3B, mostly DNA damage response genes (*ATM*, *ATR*, *BARD1*, *BRIP1*, *CHEK1*, *ERCC2*, *FANCA*, *MLH1*, and *MRE11*) together with *NF1*, *KIT*, *PDGFRA*, *PTCH1*, and *SMARCA4*; and *ARID1A* and *FBXW7* (Level 4). Actionable alterations were largely different between paired tumors. Only two pairs shared an actionable alteration, in each case the same *PIK3CA* hotspot mutation (Level 1). In six of seven pairs, the BCBM harbored at least one actionable alteration absent from the matched PBC, whereas one BCBM had no actionable alteration despite seven in its matched PBC (Supplementary Figure 2C). BCBM may provide different actionable alterations that do not present in PBC profiling.

A further comparison of mutation frequencies between BCBM and PBC revealed that 16 genes were significantly more frequently mutated in PBC than in BCBM (Figure 4C). *CUX1* was the most frequently mutated gene in PBC (5 of 8 vs. 1 of 19 BCBM; *P* = 0.004), followed by *FANCA* (4 of 8 vs. 0 of 19; *P* = 0.004) and *BRCA1* and *MGA* (each 4 of 8 vs. 1 of 19; P = 0.017). Collectively, these results suggest that PBCs harbor a distinct set of somatic mutations that are largely absent in brain metastases, which may reflect divergent evolutionary trajectories during metastatic dissemination to the brain.

### DNA damage response and repair pathways may be associated with BCBM post-pCR

When stratified by NAC response, thirteen genes were recurrently mutated exclusively in the NAC-pCR cohort, including *KNSTRN* (3/8, 38%; *P* = 0.057), a gene encoding a centromere-associated protein involved in chromosome division, mitosis, aneuploidy, and genomic instability^34–36^ (Figure 5A). GO enrichment analysis of these genes in NAC-pCR BCBM revealed coherent biological themes (Figure 5B). The most significantly enriched biological processes included response to estradiol *(P = 0.0013),* response to xenobiotic stimulus *(P = 0.011),* regulation of double-strand break repair *(P = 0.017),* and DNA repair *(P* = 0.029), along with cellular responses to EGF, TGF-β, and mechanical stimuli. In addition, NAC-pCR BCBM exhibited a trend of higher TMB than those from NAC-RD patients (median: 18.57 vs 10.68 mutations/Mb; *P* = 0.11; Figure 5C). These results suggest that brain metastases following pCR may be driven by alterations in DNA damage response and stress-adaptation pathways, although larger cohorts will be needed to confirm these associations.

**Figure 5.**
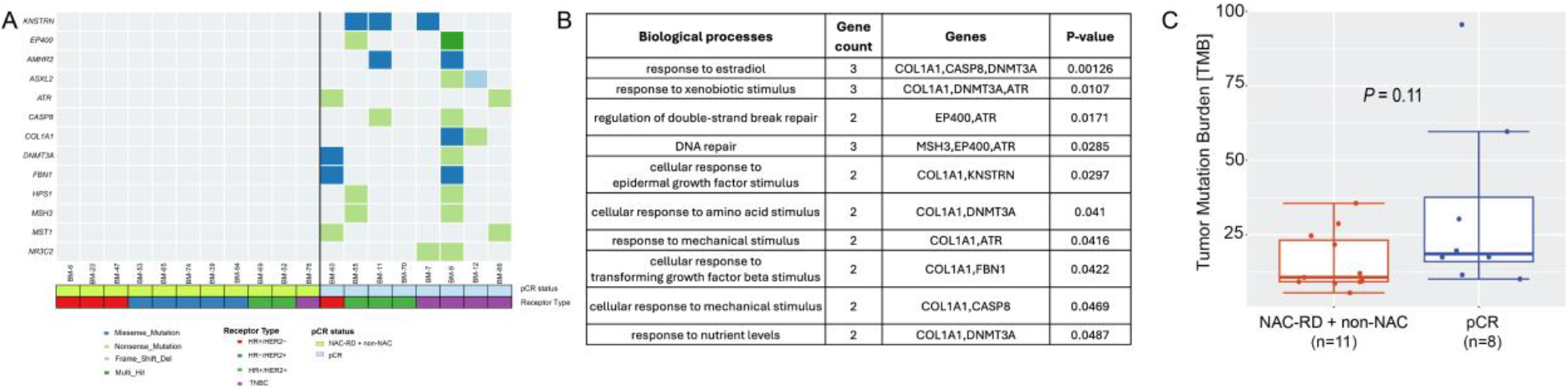
Mutational features of breast cancer brain metastases in patients with pathologic complete response. **(A)** Comparison of gene-level mutation frequencies between NAC-pCR BCBM patients and other BCBM patients. **(B)** Gene Ontology biological process (GO-BP) enrichment analysis based on genes recurrently mutated in NAC-pCR BCBM. **(C)** Comparison of tumor mutational burden in BCBM patients with and without pCR (NAC-RD + non-NAC). P values were calculated with the Mann–Whitney U test. BCBM, breast cancer brain metastases.

To place the genomic findings in post-pCR BCBM in context, the most frequently altered genes in each cohort were identified and compared between our BCBM after pCR and pretreatment PBCs from patients who achieved pCR in the TransNEO cohort^33^, separately for TNBC and HER2+ disease (Table 3; full variant lists in Supplementary Table 1). In TNBC, low frequency of *TP53* sequence variants in post-pCR BCBM compared to TransNEO pCR primaries (25.0% vs 93.8%) was observed, with an opposite trend of *TTN* as 100% in BCBM vs 31.3% in primaries. In HER2+ disease, enrichment of *TP53* alteration was present in all 3 post-pCR BCBM (100%) compared to 13 of 20 pCR primaries (65.0%), with a similar higher trend of *PIK3CA* and *DCDC1* alterations found in BCBM samples. Given the small sample sizes and differences in tissue site, fixation, and variant calling (tumor-only in our cohort), this comparison was descriptive and was not tested statistically.

**Table 3.** Most frequently altered genes in BCBM after pCR (our) and in pretreatment PBC from patients who achieved pCR (TransNEO) by subtype.

| TNBC with pCR: |  |  |
| Gene | TransNEO pretreatment PBC [n = 16] | our BCBM [n=4] |
|---|---|---|
| *TP53* | 15 out of 16 | 1 out of 4 |
| *TTN* | 5 out of 16 | 4 out of 4 |
| *DNAH5* | 5 out of 16 | 2 out of 4 |
| *MT-ND4* | 5 out of 16 | 0 out of 4 |
| HER2+ with pCR: |  |  |
| Gene | TransNEO pretreatment PBC [n = 20] | our BCBM [n=3] |
| *TP53* | 13 out of 20 | 3 out of 3 |
| *PIK3CA* | 5 out of 20 | 2 out of 3 |
| *DCDC1* | 3 out of 20 | 2 out of 3 |
| *MT-ND2* | 3 out of 20 | 0 out of 3 |
| *MUC16* | 3 out of 20 | 3 out of 3 |
| *RGS7* | 3 out of 20 | 1 out of 3 |
| *ZC3H6* | 3 out of 20 | 2 out of 3 |

BCBM, breast cancer brain metastasis; pCR, pathologic complete response; non-NAC, no neoadjuvant chemotherapy; PBC, primary breast cancer.

## Discussion

In this retrospective study of patients with 74 resected BCBM and matched PBC, we characterized the clinicopathologic features, receptor conversion, clinical outcomes, and genomic features according to receptor subtypes, NAC status, and pathologic response. Several interesting findings were identified.

First, primary TNBC and HER2+ breast cancer patients developed brain metastases significantly faster than HR+/HER2− patients. In further PBC receptor subtype-stratified analysis (Figure 3C), patients with TNBC who had residual disease following NAC showed a significant shorter BMFI compared with those in other treatment groups (*P* = 0.02). In contrast, BMFI did not differ significantly within HER2-positive or HR+/HER2− PBC according to NAC response. Second, all 18 BCBM patients in the NAC-pCR group had either TNBC or HER2-positive PBC, most of them were clinically node-positive (14/18). It was shown that patients who achieved pCR were more likely to present with brain-only metastases than those in NAC-RD group and those who had not received NAC. However, no significant differences were observed among the three groups in either brain metastasis-free interval (BMFI) or brain metastasis overall survival (BMOS). Third, in this cohort, receptor conversion between PBC and matched BCBM was seen in 21 of 74 (28.4%) patients and was significantly associated with prior NAC. Notably, the association between NAC and receptor conversion was subtype-dependent, being more pronounced in primary HER2-positive tumors but not observed in TNBC. Fourth, all 5 receptor conversions in NAC-pCR group were HER2-positive primaries (5 of 10), and none in triple-negative primaries. Fifth, 24 of 42 (57.1%) HER2-negative BCBM were HER2-low or HER2-ultralow, irrespective of NAC group. Sixth, the whole-exome sequencing findings were exploratory, but support heterogeneity of genomic profiles and some mutational pattern differences between PBC and BCBM.

Several clinicopathologic factors have been reported with an increased risk of developing BCBM in patients with breast cancer, including inflammatory breast cancer, HER2 positivity, higher Ki-67, lymphovascular invasion, adjuvant chemotherapy, grade III, and higher T/N-status while ER/PR positivity, older age, endocrine therapy, lobular histology, grade II, and lower T-status were associated with decreased risk^37^. Consistent with prior reports^38,39^, we observed that patients with HER2-positive and TNBC PBC developed brain metastases significantly faster than HR+/HER2− patients, with median BMFI 27, 29 and 105 months, respectively. These findings further underscore the distinct patterns of CNS involvement across breast cancer molecular subtypes. Additionally, in the PBC receptor subtype-stratified analysis, patients with TNBC who had residual disease following NAC showed a significant shorter BMFI compared with those in other treatment groups.

BCBM post pCR in our study have either HER2 positive or triple negative PBC, with 77.8% clinically node positive. Studies have reported that pretreatment nodal involvement was associated with higher risk of distant and CNS relapse after pCR^10,11^. Brain imaging is currently recommended only for patients with suspicious CNS symptoms^40^. Further studies need to explore whether selected node-positive patients would benefit from surveillance after pCR.

An important finding in our cohort was the higher proportion of brain-only metastases among patients who achieved pCR following NAC, which is consistent with studies of relapse pattern in unselected neoadjuvant cohorts. The GAMBIT study of triple-negative breast cancer reported that 5-year cumulative incidence of isolated CNS relapse was not significantly different between patients achieving pCR and those with residual disease (2.6% vs. 2.1%, *P* = 0.443), despite a substantially higher proportion of CNS-only relapse among patients with pCR who developed distant recurrence (37.7% vs. 7.0%)^41,42^. In a nationwide HER2-positive registry, the brain was involved in 49.2% of first distant recurrences after pCR compared with 26.8% without pCR, largely because non-brain recurrences were infrequent after pCR^43^. Isolated CNS recurrence was likewise the predominant pattern of CNS relapse after pCR also was reported by De Moura Leite et al (82.4% vs. 43.6% of CNS events)^9^. The present cohort included only patients who developed brain metastases and therefore current study describes the pattern of relapse, not its risk.

Interestingly, prior pathologic response to NAC was not associated with significant differences in survival following BCBM diagnosis in our cohort. Although pCR is generally associated with favorable long-term outcomes, it does not eliminate the possibility of distant recurrence, particularly in the CNS^44^. One possible explanation is that tumor cells with the capacity for CNS dissemination may have seeded the brain before the initiation of NAC and subsequently persisted despite a complete pathologic response in the PBC. The distinct CNS microenvironment may provide a favorable niche for these disseminated cells to survive and eventually develop into clinically detectable metastases. Previous studies have suggested that achieving pCR does not necessarily translate into a reduced risk of CNS relapse: Ferraro et al. reported comparable cumulative incidences of CNS metastases between HER2-positive breast cancer patients with and without pCR following NAC and dual HER2-targeted therapy (2.4% vs. 2.0%), although CNS recurrences occurred later in patients achieving pCR (median 19 vs. 6.5 months)^11^. These findings highlighted the potential dissociation between pathologic response in the PBC, and the control of pre-existing disseminated tumor cells.

Beyond these observations, we found that receptor status changed between PBC and BCBM in 28.4% of matched pairs, with HR loss as the most frequent conversion, followed by HR gain, HER2 loss and HER2 gain. Similarly, literatures have reported a conversion rate in resected BCBM between 21% to 44%, with HR gain and loss accounting for most of the events^13,15,45,46^. HR loss in BCBM was correlated with adverse clinical outcomes in some reports^17,47,48^.

The clinically significant findings of our data indicated receptor conversion rates differed by PBC subtype, with highest (52.4%) occurred in HR+/HER2+ PBC (Figure 2A); as well as differed significantly according to NAC exposure and treatment response (Table 2, Figure 2B), especially occurred more in HER2-positive PBC with NAC treatment. The finding may reflect differences in tumor plasticity and treatment response across subtypes. Consistent with this observation, a PAM50-based study of 123 paired primary and metastatic tumors reported no intrinsic subtype switching among basal-like tumors, compared with 55.3% conversion among Luminal A tumors^50^. The present data suggest that treatment-associated receptor change is also reflected in the later brain metastasis. These results underscore the importance of assessing receptor status in metastatic tissue, particularly in patients with HER2-positive tumors who develop BCBM following NAC.

The higher frequency of receptor conversion following NAC, particularly HR and HER2 loss, suggests that systemic chemo and target treatment may reshape tumor heterogeneity by selecting for subpopulations with reduced receptor expression. This interpretation is consistent with previous reports of receptor alterations in residual breast tumors following NAC^49^. Adjuvant endocrine and HER2 target therapy was also given to patients who did not receive NAC, and NAC-treated patients had more advanced disease at presentation. The potential contribution of intracranial radiotherapy prior resection to receptor discordance in BCBM also warrants consideration. In our cohort, 50% patients received prior intracranial radiotherapy and distributed no difference within the three treatment groups (Table 1). These findings further support the possibility that receptor discordance reflects the complex interplay of tumor heterogeneity, clonal evolution, and treatment-related selection pressures rather than the effect of a single therapeutic modality.

HER2-low or HER2-ultralow expression was identified in 57.1% of HER2-negative BCBM, with similar frequencies across NAC groups. HER2-low expression was present in 68.8% of HR+/HER2− and 38.5% of triple-negative BCBM, compared with 60% and 63.6% in a previous resected series^51^. Trastuzumab deruxtecan improved outcomes in HER2-low metastatic breast cancer^52^, and intracranial responses have been reported in small cohorts with active HER2-low brain metastases^53^, although intracranial efficacy has not been established in randomized trials. Detailed HER2 expression data were unavailable in most PBC cases, limiting our ability to systematically evaluate HER2-low and HER2-ultralow status conversion. In the seven evaluable HER2-negative pairs, all PBC were HER2-low and four BCBM were HER2-ultralow or HER2-null. Previous data from our institution showed a shift from HER2-low to HER2-0 is the most frequent change across metastatic sites^54^. However, there was no confirmatory HER2-null PBC available to assess gain of expression in our data. According to our group recent publication, scoring at the null/ultralow boundary is the least reproducible tier^55^. These data support reporting the full HER2 immunohistochemistry category on resected BCBM, interpreted together with the PBC result^22^.

The molecular mechanisms underlying subtype conversion remain incompletely understood and likely involve a combination of genetic or epigenetic alterations, intratumoral heterogeneity, clonal selection under therapy, and adaptation to the brain microenvironment^56–60^. BCBM may originate from a subclone that was under-sampled or absent in the PBC testing blocks, consistent with branched evolution observed in other metastatic contexts^61,62^. Alternatively, systemic therapy may exert selective pressure that enriches resistant clones with brain-tropic competence.

The whole-exome sequencing in our sample is exploratory. Although *TP53* remained one of the most frequently mutated genes in our cohort (42%), consistent with its established role as a recurrent driver in BCBM, the most prevalent one was *KMT2D* (47%), accompanied by recurrent *KMT2C* mutations (26%). The mutation frequency of those genes was notably higher than that reported in a recent systematic review of 167 BCBM samples, in which *KMT2D* and *KMT2C* were detected in only 4% and 6% of cases, respectively^50^. The enrichment of mutations in *KMT2C* and *KMT2D*, both core components of the COMPASS-like histone H3K4 methyltransferase complex, suggests a potential role for epigenetic dysregulation in brain metastatic progression^56–60^. *KMT2C/D* loss-of-function mutations have been increasingly implicated in tumor evolution, therapy resistance, and altered enhancer activity in breast and other cancers^61,62^, and their convergent enrichment in our brain metastasis cohort warrants further mechanistic investigation.

Furthermore, exploratory genomic profiling revealed a distinct pattern of somatic alterations in BCBM from patients who achieved pCR following NAC. Thirteen genes harbored mutations exclusively detected in the NAC-pCR group, including *KNSTRN* (3/8, 38%) and twelve additional genes, each mutated in 2 of 8 cases (25%). Among these alterations, mutations in *ATR, MSH3*, and *EP400* were of particular interest because of their roles in DNA damage response and repair-associated processes, whereas *KNSTRN* is involved in chromosome segregation and chromosomal stability. Other affected genes were implicated in epigenetic regulation, apoptosis, and extracellular matrix-associated signaling, suggesting a heterogeneous spectrum of molecular alterations in this subgroup.

Gene Ontology enrichment analysis further highlighted biological processes related to DNA repair and the regulation of double-strand break repair, as well as responses to estradiol, xenobiotic stimuli, EGF, TGF-β, and mechanical stimuli. These findings suggest potential involvement of DNA damage response and broader cellular stress-adaptation pathways in the molecular landscape of BCBM following pCR. Consistent with these observations, TMB was numerically higher in the NAC-pCR group than in the NAC-RD group (median, 18.57 vs. 10.68 mutations/Mb), although this difference did not reach statistical significance (*P* = 0.11). Taken together, these exploratory findings suggest that BCBM arising in patients who achieve pCR may harbor distinct genomic features involving genome maintenance and cellular stress-response processes. However, whether these alterations contribute functionally to CNS metastatic progression remains unknown and warrants further investigation in larger cohorts with matched primary and metastatic samples and functional validation.

External dataset of primary pretreatment tumors from patients who achieved pCR in the TransNEO cohort^33^ was used to compare with our BCBM post pCR. The descriptive comparison of most frequently altered genes in each cohort was identified (Table 3). The low frequency of *TP53* sequence variants in our TNBC post-pCR BCBM (1 of 4) contrasts with the enrichment of *TP53* alterations reported in large brain metastasis series^63,64^, which may reflect limited sensitivity in low-cellularity FFPE tissue or inactivation by copy-number loss^65^, which was not assessed in this study.

This study has several limitations. First, its retrospective design and inclusion of only patients who underwent neurosurgical resection may have introduced selection bias and limited the generalizability of our findings to the broader BCBM population. Patients selected for surgery may differ from those managed with stereotactic radiosurgery, whole-brain radiotherapy, or systemic therapy alone in terms of intracranial disease burden, extracranial disease status, and performance status. Second, because all patients had brain metastases, the study cannot estimate the risk of CNS relapse after pCR. Third, since significant portion of patients were transferred to our institution after diagnosis of brain metastasis, some PBC receptor status was taken from outside reports when slides were unavailable, limit our ability to assess the receptor status and to further evaluation HER2 low and ultralow status. Finally, the relatively small WES cohort limits the statistical power of genomic comparisons. Tumor-only sequencing without matched normal tissue limits the ability to distinguish somatic from potential germline alterations. The mutation and pathway enrichment analyses were exploratory in nature. Functional studies are needed to establish the biological relevance of these genomic alterations and their potential contribution to CNS metastasis.

In conclusion, among patients undergoing surgical resection for BCBM, prior pCR following NAC was associated with a greater proportion of brain-only metastatic presentation but not with significantly different survival after BCBM diagnosis, and receptor conversion was most frequently found in HER2-positive PBC treated with NAC, including half of those achieving pCR. More than half of HER2-negagtive BCBM were HER2-low or HER2-ultralow. Exploratory genomic profiling identified alterations confined in NAC-pCR BCBM involving DNA damage response and other cellular processes, together with enrichment of DNA repair and stress-response-related biological processes and a trend toward higher TMB. These findings support routine retesting of ER, PR, and HER2, with reporting of the full HER2 category, on resected BCBM; suggest NAC-pCR BCBM may represent a distinct clinical presentation of brain metastasis; highlight potential clinical and molecular differences in surgically treated BCBM according to prior pathologic response; and provide a foundation for further investigation in larger, independently validated cohorts.

## Data Availability

All data produced in the present study are available upon reasonable request to the authors

## Acknowledgment

Declaration of generative AI and AI-assisted technologies in the manuscript preparation process

During the preparation of this work, the authors used Claude (Anthropic) and Open Evidence to assist with typesetting and polishing the language to improve the manuscript’s readability. After using this tool/service, the authors reviewed and edited the content as needed and took full responsibility for the published article.

## Author contributions

BN, HG, and JX conceived and designed the study and drafted the manuscript. DSC and SH provided bioinformatics technical support, NGS analysis support, and writing. BN, HG, and SW performed slide review. DSC, SH, HH, SW, LH, XL, VDZ, AGK, CA, GPC, MGP and CFC contributed to methodology development, review and revision. HG and JX supervised the study and gave final approval of the manuscript. All authors read and approved the manuscript.

## Data Availability Statement

The data supporting this study’s findings are available from the corresponding author upon reasonable request.

## Funding Statement

This research was supported in part by the Startup Fund from Department of Pathology at the University of Alabama at Birmingham (to HG), and in part by the Startup Fund and Impact Award from the Heersink School of Medicine at the University of Alabama at Birmingham (to JX), the Elsa U. Pardee Foundation (to JX), and the Breast Cancer Research Foundation of Alabama (to JX).

## Declaration of Competing Interest

The authors declare no competing financial interests.

## Ethics Approval and Consent to Participate

This study was approved by the Institutional Review Board of the University of Alabama at Birmingham (IRB-300011620).

---

**Supplementary Figure 1.**
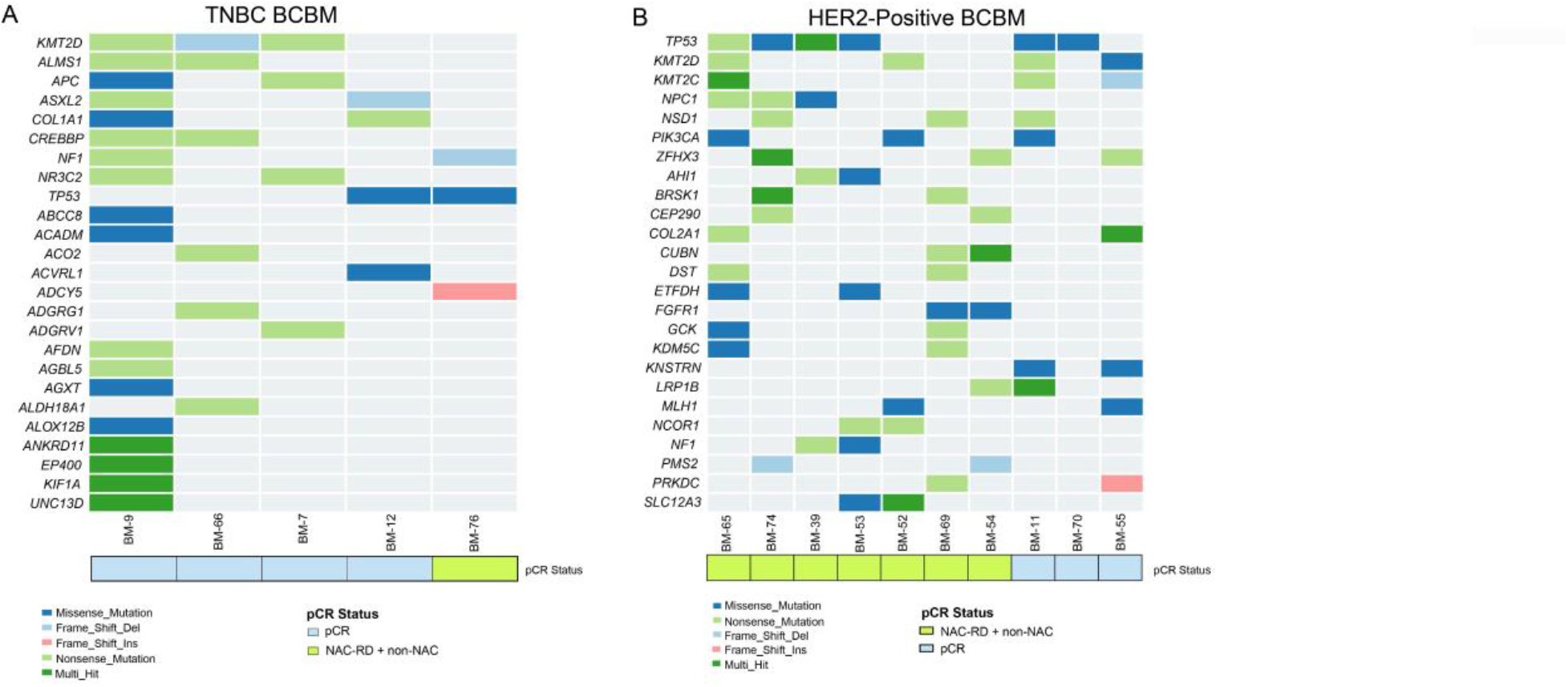
Somatic mutation landscape of BCBM stratified by pathologic complete response status within receptor subgroups. (A) TNBC BCBM (n = 5; pCR, n = 4; non-NAC, n = 1). (B) HER2+ BCBM (n = 10; pCR, n = 3; NAC-RD, n = 4; non-NAC, n = 3,). Each oncoplot shows the most frequently mutated genes. BCBM, breast cancer brain metastases; pCR, pathologic complete response; NAC-RD, neoadjuvant chemotherapy followed by residual disease; non-NAC, no neoadjuvant chemotherapy.

**Supplementary Figure 2.**
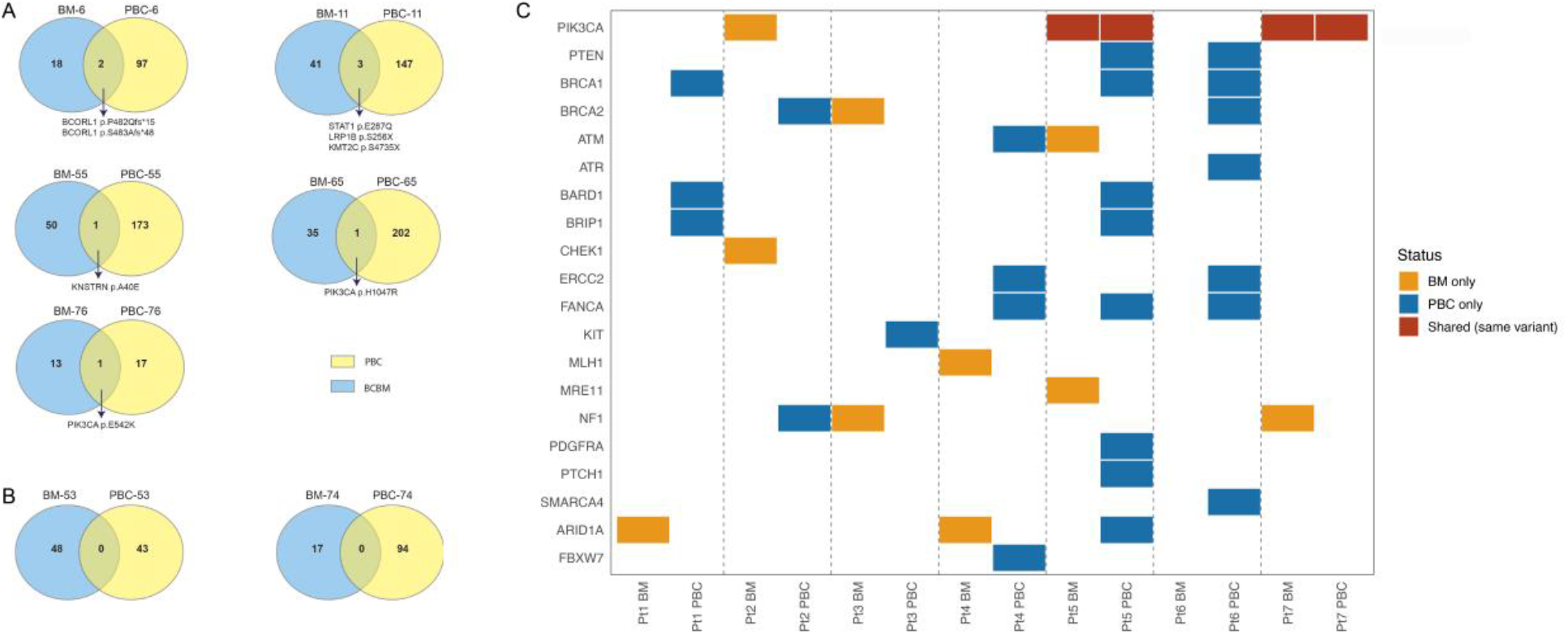
Overlap of somatic mutations between paired PBC and BCBM. (A) Five pairs in which at least one somatic mutation was shared between the PBC and the corresponding BCBM; shared variants are listed below of each diagram. (B) Two pairs in which no somatic mutation was shared. (C) Comparison of gene-level actionable alteration frequencies in paired PBC and the corresponding BCBM. BCBM, breast cancer brain metastases; PBC, primary breast cancer.

## Notes

### Competing Interest Statement

The authors have declared no competing interest.

