## Supplementary figures and images for "Resected Breast Cancer Brain Metastases and Paired Primaries: Clinicopathologic and Genomic Assessment According to Neoadjuvant Chemotherapy Response"

### Supplementary Figure 1

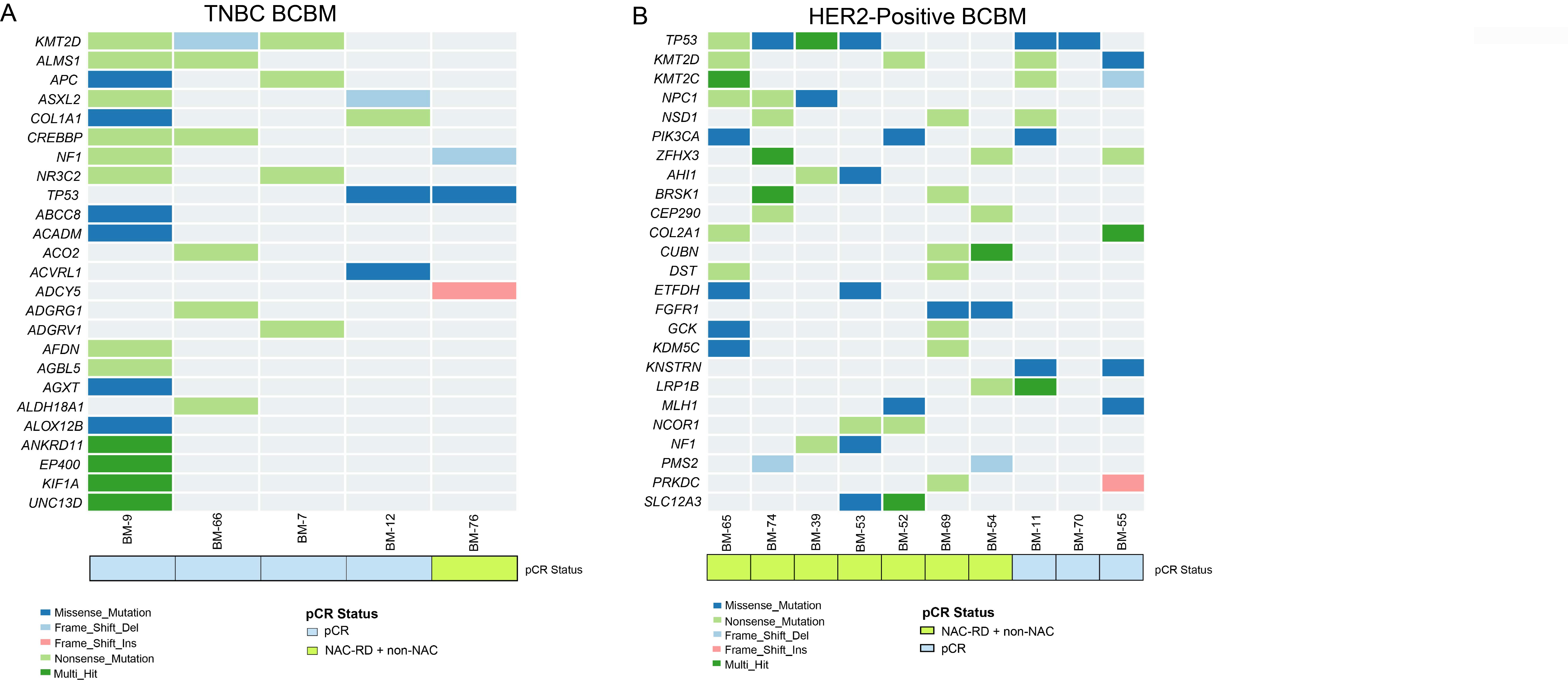

### Supplementary Figure 2

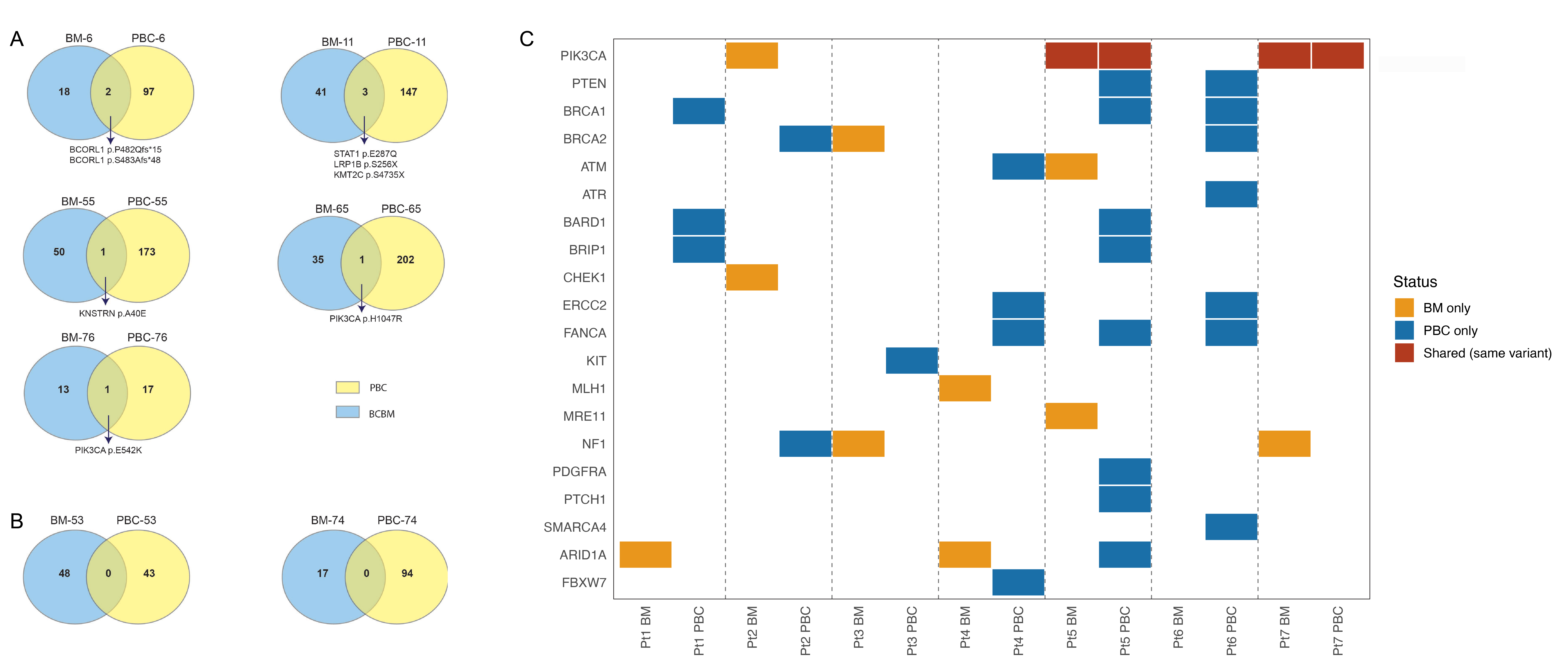
